# A Prototype Personal Cardiovascular Digital Twin Using Adaptive Filtering of Repeated Measurements: A Proof-of-Concept Study

**DOI:** 10.64898/2026.12.22.26371312

**Authors:** Tanvi Patel, Hoda El-Sayed, Daxesh Patel, Vivek Shandilya, Kamruzzaman Sarker

## Abstract

Cardiovascular risk equations use measurements from one clinical encounter and ignore later home or wearable readings. We developed a prototype digital twin that tracks repeated measurements with an adaptive Kalman filter and passes the filtered values to a 10-year coronary heart disease (CHD) model. We evaluated tracking and risk prediction separately. In 100 simulated users, the mean absolute error for systolic pressure was 1.92 mmHg (95% confidence interval 1.84–2.00) for the twin, 5.65 mmHg (5.58–5.72) for a single reading, and 1.68 mmHg (1.62–1.75) for a 14-reading mean. Systolic pressure was misclassified at the 130 mmHg threshold on 17.7% of days by a single reading, 7.7% by the twin, and 6.6% by the 14-reading mean. The 14-reading mean remained more accurate than the twin in all seven sensitivity scenarios. In 14 wearable users, the next-day resting heart-rate error was 1.255 beats/min for the twin and 0.907 for the previous reading. The risk model, fitted to a publicly distributed Framingham-derived dataset, had an area under the receiver operating characteristic curve (AUC) of 0.704 (0.660–0.745) in 1,060 held-out participants. For 10-year heart-disease death in 12,612 national survey participants, a different outcome, its AUC was 0.792 (0.763–0.823), against 0.724 for age alone. Repeated readings were far more informative than a single reading, but the filter did not improve on a simple 14-reading average. Validation with real home blood-pressure data and clinical outcomes is required before clinical use.

## I. Introduction

**C**ardiovascular disease (CVD) caused an estimated 19.8 million deaths worldwide in 2022, about 32% of all deaths [1]. In the United States it caused 919,032 deaths in 2023 [2]. High blood pressure, the most common modifiable risk factor, affects about 47% of US adults [3].

Clinical risk equations use measurements obtained at a defined assessment, while home and wearable measurements may vary over time. The original Framingham equations and general risk profile are established models [4], [5], while the American Heart Association PREVENT equations provide a contemporary framework for 10- and 30-year total CVD, atherosclerotic CVD, and heart-failure risk in adults aged 30–79 years without known CVD [6]. They succeed the Pooled Cohort Equations [7] and are used to guide treatment decisions in the 2025 US high blood pressure guideline [8]. This study develops a new model using a publicly distributed Framingham-derived dataset; it does not implement the published Framingham equations or PREVENT. Repeated out-of-office blood-pressure measurements can support clinical assessment, but diagnosis should follow established measurement protocols and clinical guidance [9].

Cardiovascular digital twins have been described as patient-specific computational representations that are updated with patient data and used to forecast states or evaluate interventions [10], [11]. Published cardiac examples often rely on detailed imaging or mechanistic models. The present work explores a simpler statistical architecture and is an early prototype, not a validated digital twin. The distinction matters: a scoping review of 149 human digital-twin studies found that only 18 (12%) met the National Academies definition, which requires personalization, dynamic updating, and predictions that inform decisions, and only two explicitly mentioned verification, validation, and uncertainty quantification [12].

State-space methods such as the Kalman filter can estimate a latent measurement level and trend from noisy observations [13]. The noise variances it needs can be estimated from the filter’s own prediction errors [14]. Whether this filter improves clinically relevant risk estimates, beyond smoothing measurements, remains an empirical question. Prior evidence suggests that any gain may be small. Across 38 cohorts, using repeated blood-pressure and cholesterol measurements raised the C-index by 0.0040 with cumulative means and 0.0023 with longitudinal models [15]. In the ARIC cohort, a cumulative average performed about as well as more complex models [16]. We therefore evaluated tracking separately from risk prediction and used simple averages as comparators.

This study had three aims: (1) develop and internally evaluate a 10-year coronary heart disease (CHD) prediction model; (2) conduct an exploratory assessment against a related but non-equivalent heart-disease mortality outcome in the National Health and Nutrition Examination Survey (NHANES); and (3) evaluate tracking, forecasting, and simulated action-effect estimation using synthetic data and real wearable heart-rate data.

## II. Methods

### A. Study Design

This study developed a prediction model and evaluated a tracking algorithm, with reporting guided by TRIPOD+AI [17]. Four data sources were used for separate purposes (Table I). All data were de-identified and publicly available or open; no new participants were recruited.

**TABLE I.** Data Sources and Their Roles.

| Source | Role | People | Measurements | Outcome |
|---|---|---|---|---|
| Publicly distributed Framingham-derived dataset [18] | Risk-model development and held-out internal evaluation | 4,240 | One examination | CHD within 10 years (15.2%) |
| NHANES 1999–2008 with the 2019 public-use Linked Mortality File [19], [20] | Exploratory cross-outcome mortality assessment | 12,612 | One examination | Heart-disease death within 10 years (1.42%) |
| Simulation | Twin tracking, forecasting, and action effects with known truth | 100 | Daily, 120 days | Not applicable |
| PMData [21] | Twin tracking on real wearable data | 16 (14 analyzed) | Daily resting heart rate, about 5 months | Not applicable |

### B. Predictors

Fourteen predictors were used: sex, age, current smoking, cigarettes per day, blood pressure medication, prevalent stroke, prevalent hypertension, diabetes, total cholesterol, systolic and diastolic blood pressure, body mass index (BMI), heart rate, and glucose. Missing predictor values were imputed with the training-set median, fitted inside each cross-validation fold.

### C. Risk Model Development

Two candidates were compared: L2-penalized logistic regression (*C* = 0.01, standardized inputs) and histogram gradient boosting (depth 3, learning rate 0.05, 300 iterations) with monotonic constraints on risk-increasing predictors and isotonic calibration. The data were split once into a development set (75%, *n* = 3,180) and a held-out test set (25%, *n* = 1,060), stratified on the outcome (seed 42). The winner was chosen by mean five-fold stratified cross-validation on the development set, before the test set was used. The selection metric was accuracy at a 20% risk threshold, with area under the receiver operating characteristic curve (AUC) and then Brier score as tie-breakers. The selected model was refit on all 4,240 rows for the application. The 20% threshold was a methodological choice without an established clinical rationale.

Held-out metrics are reported with 95% percentile bootstrap confidence intervals (CIs; 1,000 resamples). Calibration was assessed by slope, calibration-in-the-large, and tenths of predicted risk [22], [23]. Net benefit at the 20% threshold was calculated by decision-curve methods [24].

### D. Exploratory NHANES Mortality Assessment

Adults aged 32–70 years from NHANES cycles 1999– 2000 to 2007–2008 were included. Participants reporting prior CHD, angina, or myocardial infarction were excluded, as were those without measured systolic blood pressure or total cholesterol. Blood pressure was the mean of available readings; a diastolic value of 0 was treated as missing. NHANES variables were mapped to the 14 predictors; glucose was available only in the fasting subsample. The public-use mortality files include perturbations to selected follow-up times and underlying causes of death, which can affect cause-specific mortality analyses [19].

The outcome was death with heart disease as the underlying cause (`UCOD_LEADING` = 001) within 120 months of examination, using the public-use Linked Mortality File [19]. Deaths from other causes counted as non-events. Participants whose vital status or follow-up did not establish 10-year outcome status were excluded. Because the development outcome was incident CHD and the NHANES outcome was heart-disease mortality, this analysis cannot establish external validity or calibration for incident CHD. The saved model was applied without retraining; missing predictors were filled with the medians of the 4,240 Framingham-derived records.

For this exploratory analysis we report AUC with a bootstrap 95% CI (1,000 resamples), average precision, Brier score, calibration slope and intercept [22], [23], and recall and precision at the 20% threshold. We also compared the model’s AUC with that of age alone, using a paired bootstrap of the same participants. As sensitivity analyses, both AUCs were recalculated with the two-year examination weights and after excluding participants who reported a prior stroke.

### E. Digital Twin Engine

Each measurement (systolic and diastolic blood pressure, heart rate, BMI, total cholesterol, glucose) is tracked by its own two-state Kalman filter [13]. The hidden state is the person’s true level *ℓ*_*t*_ and its daily trend *b*_*t*_:

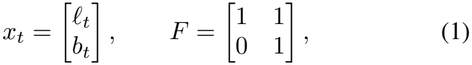

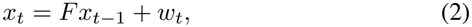

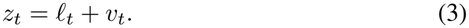

Here *z*_*t*_ is the reading, *w*_*t*_ is process noise with covariance *Q* = diag(*q, q*/200), and *v*_*t*_ is measurement noise with variance *R*. For a gap of several days the prediction step is applied once per day. At each reading the twin predicts the value, compares it with the real one, and corrects its state. After 14 prediction errors, *R* is re-estimated from the person’s own recent errors,

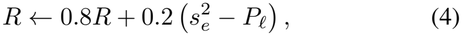

where 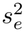 is the variance of the last 30 prediction errors (or all of them if fewer) and *P*_*ℓ*_ is the variance of the level estimate after the correction step. The filter therefore adapts to how noisy each person’s readings are. Starting values of *R* and *q* were set per measurement (for example, *R* = 40 mmHg^2^ and *q* = 0.15 mmHg^2^ per day for systolic blood pressure).

The twin’s current state, combined with the person’s fixed profile (sex, birth year, smoking, medication, diabetes, stroke, hypertension), is passed to the risk model to give the twin’s 10-year risk (Fig. 1). Unmeasured values use the median of the training data. The twin also gives a 30-day forecast, what-if risk under changed values, and an action-effect estimate: the mean systolic blood pressure in the last week of a labeled action (for example, low salt) minus the mean in the week before it started.

**Fig. 1.**
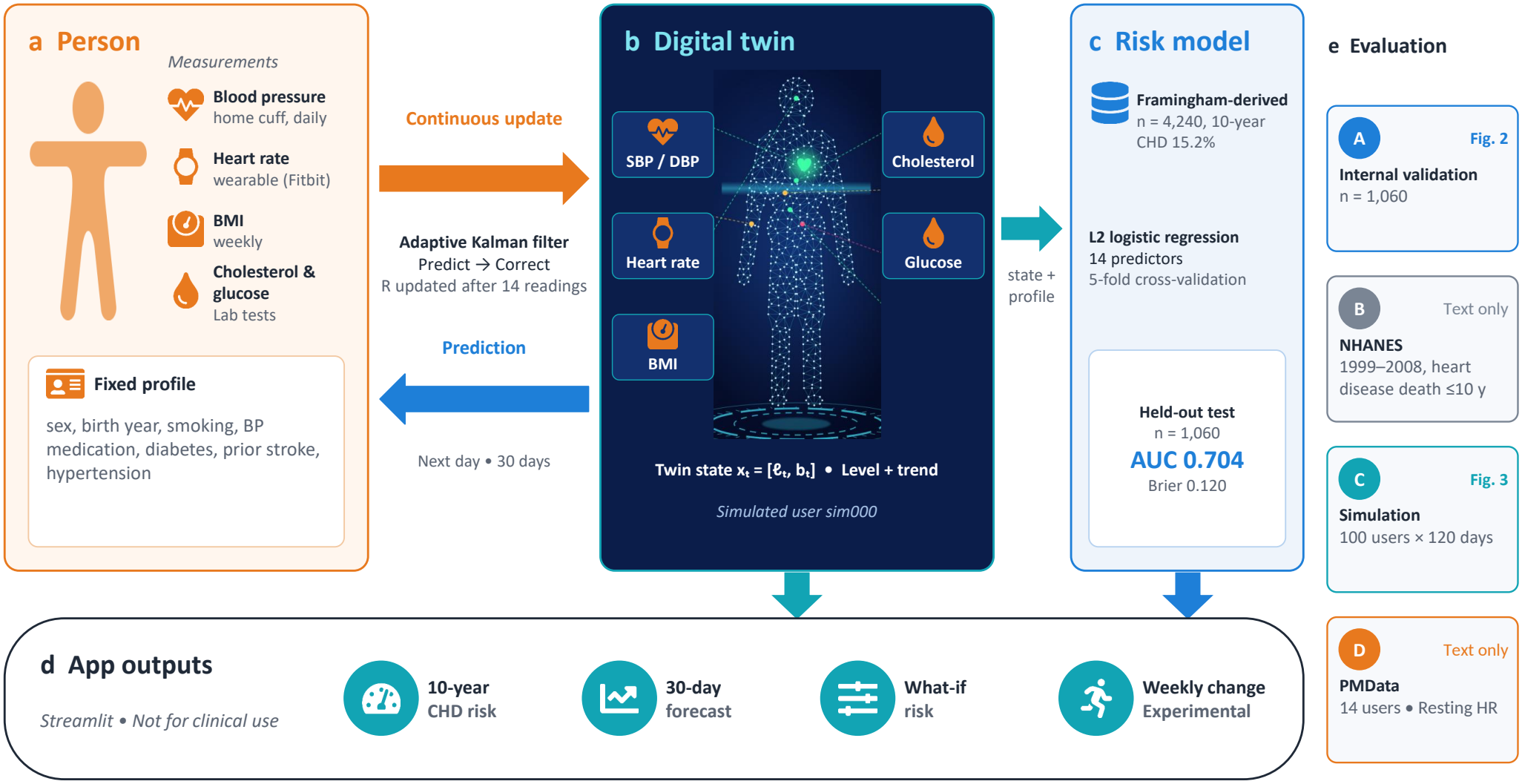
Twin architecture. Readings are filtered per person, and the twin’s state feeds the risk model. SBP: systolic blood pressure; DBP: diastolic blood pressure; HR: heart rate.

### F. Twin Evaluation

#### 1) Simulation

One hundred users were simulated for 120 days with seed 42. Each user’s true systolic blood pressure, diastolic blood pressure, and heart rate followed a personal baseline (means 128 mmHg, 80 mmHg, and 72 beats/min; standard deviations (SDs) 14, 9, and 8), a small linear drift, and a slow random walk. Readings added independent noise (SD 7 mmHg, 5 mmHg, and 5 beats/min), and 15% of days had no reading. From day 60, half the users started a real action that lowered true systolic pressure by 3–8 mmHg over 14 days (diastolic by half that); the other half started a placebo action with no effect.

#### 2) PMData

Daily resting heart rate from each participant’s Fitbit was replayed through the twin. Days recorded as 0 (no data) were removed, and participants with fewer than 10 valid days were excluded.

#### 3) Metrics

Self-correction was measured by the mean absolute error of the twin’s one-step-ahead prediction, compared with two baselines: the previous reading (same as yesterday) and the mean of the previous seven readings. In simulation we also measured how far the twin’s state and the raw reading were from the true value, after a one-week warm-up, and compared estimated with true action effects. In exploratory analyses, we compared the twin’s state and its one-step predictions with trailing 7- and 14-reading means of the same readings, and compared its 30-day forecast with the twin’s current level held constant. Simulation results are reported with 95% percentile bootstrap CIs that resampled users.

#### 4) Clinically interpretable accuracy

For systolic pressure in the simulation, we calculated for each user the percentage of days on which each estimate was within 5 mmHg of the true value, and the percentage on which the estimate and the true value fell on opposite sides of 130 mmHg, the systolic threshold for stage 1 hypertension in the US guideline [8]. These exploratory analyses used the same post-warm-up days as the tracking analysis.

#### 5) Sensitivity analyses

The base simulation uses independent, constant-variance noise, which is close to what the filter assumes. We therefore repeated the systolic tracking comparison in seven scenarios, changing one setting at a time: reading noise SD of 3.5 or 10.5 mmHg; a true level whose random-walk SD was halved or doubled; first-order autocorrelated reading noise (correlation 0.5 between consecutive days, same variance); and a filter process variance *q* multiplied by 0.25 or 4.

### G. Application and Software

The twin runs in a publicly available Streamlit application with a personal page, a page that replays simulated participants, and a model information page. Readings are kept in temporary session storage and are cleared on reload. Analyses used Python with scikit-learn, pandas, NumPy, and SciPy.

## III. Results

### A. Risk Model: Development and Internal Validation

Logistic regression was selected using development-set cross-validation (Table II). On the held-out test set (*n* = 1,060), AUC was 0.704 (95% CI 0.660–0.745), average precision was 0.295 (0.239–0.368), and the Brier score was 0.120 (0.107–0.135). At the 20% threshold, recall was 45.3% (37.9– 53.2%) and precision was 28.7% (23.5–34.0%), compared with a 15.2% event prevalence. Calibration was close to ideal on average but imprecise (slope 0.91, 95% CI 0.70–1.14; calibration-in-the-large 0.01, *−*0.17 to 0.18; Fig. 2). A model using age alone reached an AUC of 0.645. Net benefit at the 20% threshold was 0.026 (0.010–0.043), against *−*0.060 for classifying everyone as high risk and 0 for classifying no one as high risk.

**TABLE II.** Model Comparison and Held-Out Test Performance (Framingham-Derived Data)

| Measure | Logistic regression | Gradient boosting |
|---|---|---|
| *Cross-validation (development, n* = 3,180*)* |  |  |
| AUC | 0.733 | 0.705 |
| Accuracy at 20% | 0.759 | 0.733 |
| Recall at 20% | 0.493 | 0.476 |
| *Held-out test (n* = 1,060*)* |  |  |
| AUC | 0.704 | Not tested |
| Average precision | 0.295 | Not tested |
| Brier score | 0.120 | Not tested |
| Recall / precision at 20% | 0.453 / 0.287 | Not tested |
| Balanced accuracy at 20% | 0.626 | Not tested |

**Fig. 2.**
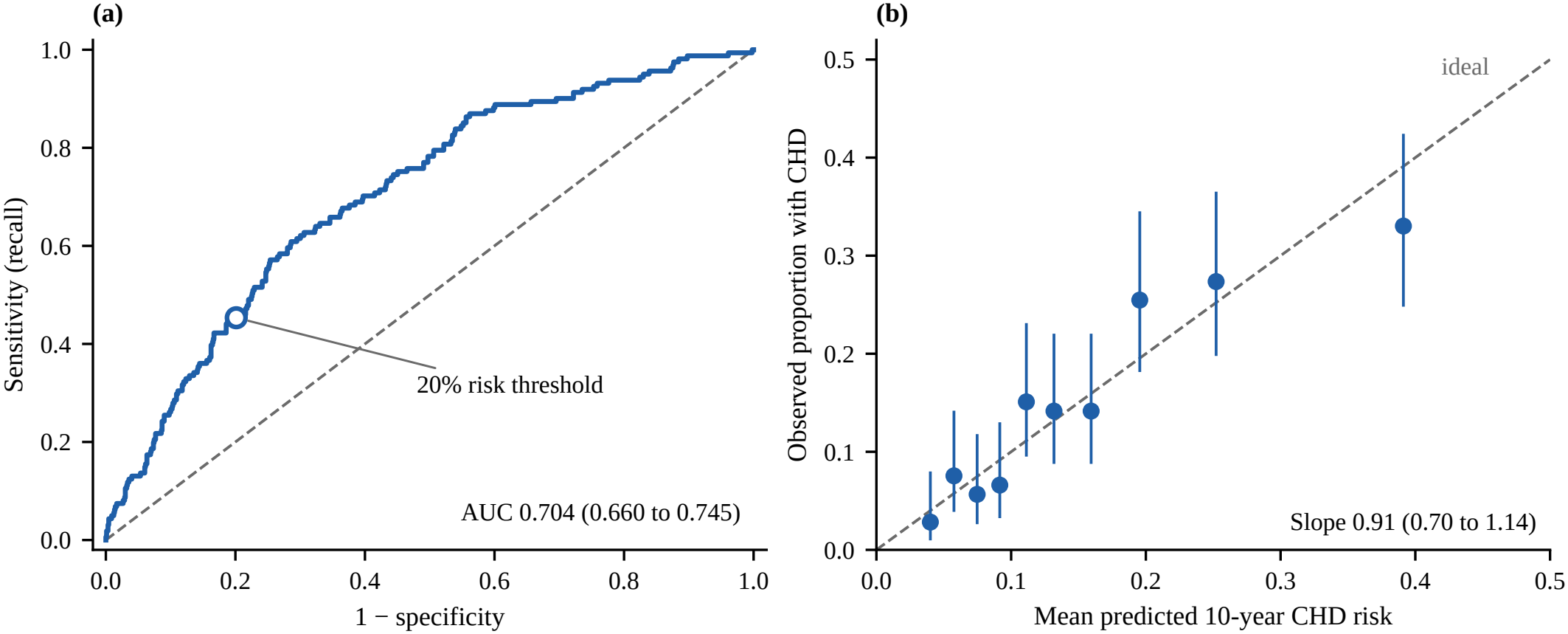
Internal validation on the held-out test set (*n* = 1,060; 161 events). (a) Receiver operating characteristic curve; the open circle marks the 20% risk threshold. (b) Observed CHD proportion against mean predicted risk in tenths of predicted risk (106 people each); bars are 95% Wilson intervals. Intervals in parentheses are 95% bootstrap intervals.

### B. Exploratory NHANES Mortality Assessment

The analysis included 12,612 participants, of whom 179 (1.42%) died from heart disease within 10 years. The AUC was 0.792 (95% CI 0.763–0.823), average precision 0.061, and Brier score 0.045. At the 20% threshold, recall was 70.9% and precision 3.7%. Mean predicted CHD risk was 15.4%. A constant prediction equal to the observed death rate would give a lower Brier score (0.014), which reflects the difference between the two endpoints. The calibration slope was 1.07 (95% CI 0.94–1.21) and the intercept *−*2.64 (*−*2.87 to *−*2.45): the slope was compatible with 1, but predicted risk was far above the observed death rate, as expected for a broader endpoint. Glucose was missing for 51.0% of participants and was filled with the Framingham-derived median. Age alone had an AUC of 0.724, which was 0.068 lower than the model (95% CI of the difference 0.042–0.092). With examination weights, the AUC was 0.789 for the model and 0.705 for age. After excluding 258 participants with a prior stroke (18 deaths), the values were 0.782 and 0.719.

### C. Twin Evaluation in Simulation

The twin’s estimate of each person’s true value was about three times closer than a single reading (Table III). For systolic blood pressure, the twin was 1.92 mmHg from the truth on average, against 5.65 mmHg for the raw reading. Simple averages of the same readings were also effective. The twin was closer to the truth than a trailing 7-reading mean (difference *−*0.22 mmHg, 95% CI *−*0.28 to *−*0.16) but farther from it than a 14-reading mean (difference 0.24 mmHg, 0.19 to 0.29). The 14-reading mean had the lower systolic error in 84 of the 100 users. Diastolic pressure and heart rate showed the same order.

**TABLE III.** Mean Absolute Distance From the True Simulated Value After Week 1, With 95% Confidence Intervals (100 Users)

| Measurement | Single reading | Twin estimate | 7-reading mean | 14-reading mean |
|---|---|---|---|---|
| Systolic pressure (mmHg) | 5.65 (5.58–5.72) | 1.92 (1.84–2.00) | 2.14 (2.09–2.20) | 1.68 (1.62–1.75) |
| Diastolic pressure (mmHg) | 3.96 (3.90–4.02) | 1.41 (1.34–1.47) | 1.58 (1.53–1.63) | 1.25 (1.20–1.31) |
| Heart rate (beats/min) | 3.98 (3.93–4.04) | 1.37 (1.31–1.42) | 1.56 (1.52–1.61) | 1.20 (1.15–1.25) |

The differences between the twin and the averages were small in clinical terms (Table IV). A single reading was within 5 mmHg of the true systolic pressure on 51.8% of days, whereas the twin and both averages were within 5 mmHg on 94% to 98% of days. At the 130 mmHg threshold, a single reading misclassified 17.7% of days and the twin 7.7%. The twin misclassified slightly more days than the 14-reading mean (difference 1.1 percentage points, 95% CI 0.4 to 2.0) and did not clearly differ from the 7-reading mean (*−*0.7, *−*1.5 to 0.1). True systolic pressure was within 5 mmHg of the threshold on 36.0% of days.

**TABLE IV.** Clinically Interpretable Accuracy for Simulated SystolicPressure (100 Users)

| Estimate | Within 5 mmHg of truth, % of days | Misclassified at 130 mmHg, % of days |
|---|---|---|
| Single reading | 51.8 (50.8–52.7) | 17.7 (14.7–20.7) |
| Twin | 96.0 (95.1–96.9) | 7.7 (5.3–10.3) |
| 7-reading mean | 94.1 (93.4–94.9) | 8.4 (6.1–10.9) |
| 14-reading mean | 98.2 (97.7–98.7) | 6.6 (4.5–9.0) |

Mean over users (95% confidence interval).

The 14-reading mean was more accurate than the twin in every sensitivity scenario, by 0.06 to 0.39 mmHg (Table V). The twin’s advantage over the 7-reading mean was not clear when reading noise was low.

**TABLE V.** Sensitivity of Simulated Systolic Tracking Error to the Simulation and Filter Settings (100 Users)

| Scenario | Single reading | Twin | 7-reading mean | 14-reading mean | Twin minus 14-reading mean (95% CI) |
|---|---|---|---|---|---|
| Base case | 5.65 | 1.92 | 2.14 | 1.68 | 0.24 (0.19 to 0.29) |
| Reading noise SD 3.5 mmHg | 2.83 | 1.16 | 1.17 | 1.10 | 0.06 (0.03 to 0.10) |
| Reading noise SD 10.5 mmHg | 8.47 | 2.71 | 3.16 | 2.35 | 0.36 (0.26 to 0.46) |
| Random walk of true level, SD halved | 5.65 | 1.84 | 2.10 | 1.57 | 0.27 (0.23 to 0.32) |
| Random walk of true level, SD doubled | 5.65 | 2.21 | 2.29 | 2.05 | 0.16 (0.09 to 0.22) |
| Autocorrelated reading noise | 5.64 | 2.82 | 3.15 | 2.44 | 0.38 (0.31 to 0.46) |
| Filter process variance ×0.25 | 5.65 | 1.90 | 2.14 | 1.68 | 0.21 (0.15 to 0.28) |
| Filter process variance ×4 | 5.65 | 2.07 | 2.14 | 1.68 | 0.39 (0.34 to 0.43) |

Values are mean absolute errors in mmHg. Positive differences favor the 14-reading mean.

For next-day prediction, the twin beat the same-as-yesterday forecast for every one of the 100 users on blood pressure and heart rate (Table VI). Its error was slightly lower than that of a 7-reading mean and slightly higher than that of a 14-reading mean, with differences of about 0.1 mmHg or beats/min or less. For weekly BMI, the twin was no better than the previous reading and worse than either average.

**TABLE VI.** One-Step-Ahead Mean Absolute Prediction Error in Simulation, With 95% Confidence Intervals.

| Measurement | Predictions | Twin | Previous reading | 7-reading mean | 14-reading mean | Users better<sup>a</sup> |
|---|---|---|---|---|---|---|
| Systolic (mmHg) | 10,165 | 6.05 (5.97–6.12) | 7.97 (7.85–8.10) | 6.09 (6.02–6.17) | 5.94 (5.86–6.01) | 100% |
| Diastolic (mmHg) | 10,165 | 4.29 (4.23–4.35) | 5.58 (5.49–5.67) | 4.32 (4.25–4.38) | 4.21 (4.15–4.26) | 100% |
| Heart rate (beats/min) | 10,165 | 4.29 (4.24–4.35) | 5.67 (5.57–5.76) | 4.34 (4.28–4.40) | 4.22 (4.16–4.28) | 100% |
| BMI (kg/m<sup>2</sup>, weekly) | 1,460 | 0.34 (0.33–0.36) | 0.34 (0.32–0.35) | 0.26 (0.25–0.27) | 0.26 (0.25–0.27) | 54% |

<sup>a</sup>Users for whom the twin beat the previous-reading forecast.

Averaged over users, the action-effect estimate was close to the truth: *−*5.35 mmHg estimated against *−*5.25 mmHg true for the real action, and *−*0.08 mmHg for the placebo. For individuals it was imprecise: the mean absolute error was 4.4 mmHg for the real action and 4.3 mmHg for the placebo. A drop of 3 mmHg or more was reported for 66% of users with the real action and for 26% of users with the placebo. Fig. 3 shows one simulated user.

**Fig. 3.**
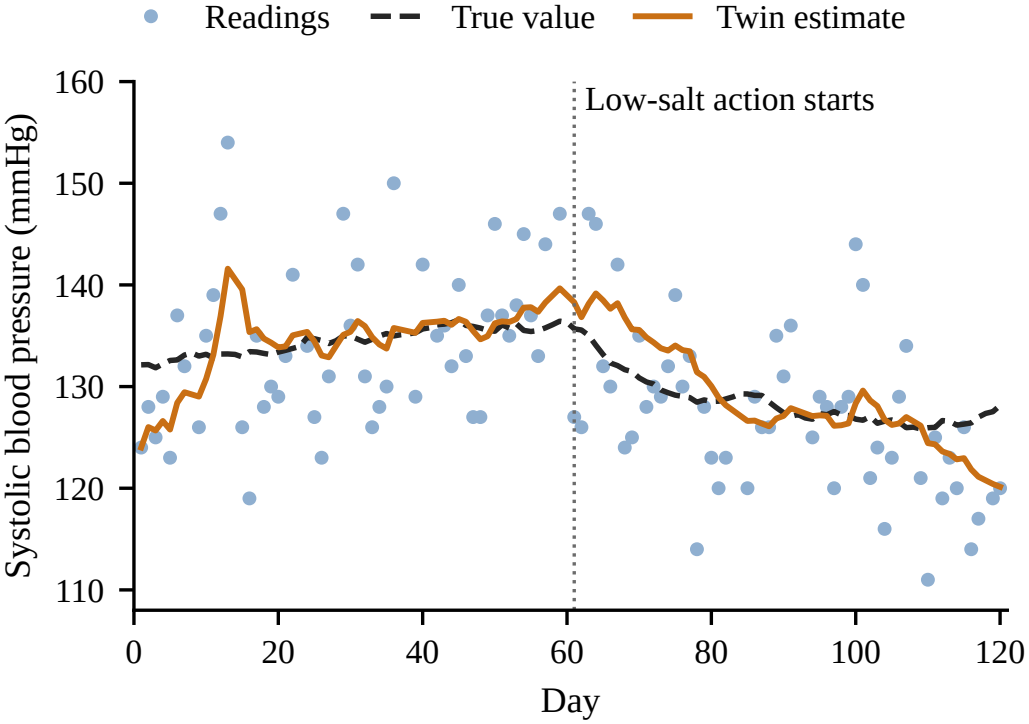
One simulated user: daily systolic readings, the true simulated value, and the twin’s estimate. The dotted vertical line marks the start of the simulated low-salt action.

Extrapolating the trend did not help over longer horizons. The 30-day systolic forecast error against the true value was 4.74 mmHg (95% CI 4.37–5.12) with the twin’s trend, 3.20 mmHg (2.90–3.52) with the twin’s current level held constant, and 3.34 mmHg (3.11–3.61) with a 7-reading mean.

### D. Twin Evaluation on Real Wearable Data

Of 16 PMData participants, 14 were analyzed, giving 1,644 one-step forecasts. The twin’s next-day resting heart-rate error was 1.255 beats/min, against 0.907 beats/min for same-as-yesterday and 1.338 beats/min for the mean of up to seven previous readings. Repeating the previous reading was therefore more accurate than the twin. This held for all 14 participants. The twin had a lower error than the seven-reading mean for 12 of the 14.

## IV. Discussion

### A. Principal Findings

This proof-of-concept study has three main findings. First, using repeated readings mattered far more than how they were combined. In simulation, a single systolic reading fell on the wrong side of 130 mmHg on about one day in six, and each of the three methods that used repeated readings more than halved that rate. Second, the adaptive filter offered no consistent advantage over simple averaging. A 14-reading mean was closer to the true value in the base simulation and in all seven sensitivity scenarios, holding the current level constant gave better 30-day forecasts than extrapolating the trend, and in real resting heart-rate data the previous reading was the best predictor. Third, the risk model had moderate discrimination for incident CHD (AUC 0.704). Its AUC for heart-disease death in NHANES was higher than that of age alone, but the outcome differed, and transportability of CHD risk remains untested.

### B. Comparison With Prior Work

Cardiovascular digital-twin research spans mechanistic and data-driven approaches, with substantial variation in data requirements and intended use [10], [11]. This framework uses routine measurements, but its risk component is a newly fitted model on a publicly distributed Framingham-derived dataset rather than an established Framingham equation. Its performance should not be compared as if it were interchangeable with current clinical equations such as PREVENT [6], which targets different outcomes and populations. In NHANES 1999–2010, PREVENT reached a C statistic of 0.890 for 10-year cardiovascular mortality [25], although the cohort, age range, and endpoint differ from ours.

Several systems share parts of this design. MyDigiTwin trained a deep-learning Cox model on 148,230 Lifelines participants and lets users explore risk under changed inputs, but does not describe updating from an individual’s repeated measurements [26]. Grösser and Hänni described a simulation model and dashboard built on a Framingham risk equation [27]. Chiang *et al*. fitted personal models to home blood-pressure and wearable data and reported a mean absolute systolic error 10.1% lower than that of an autoregressive integrated moving average (ARIMA) model [28]. In a secondary analysis of a randomized trial in type 2 diabetes, a digital-twin-guided lifestyle program lowered systolic pressure by 7.6 mmHg at 1 year, against 3.2 mmHg with standard care [29]. Unlike the last two, the present study has no real blood-pressure series.

Two of the present authors previously compared support vector machine and naive Bayes classifiers on two small UCI datasets of 270 and 299 records, with accuracies of 85–93% [30]. Those values should not be compared with the present results. The earlier models classified heart disease status and survival in small samples, whereas the present model predicts 10-year incident CHD, where a rule that predicts no events is already 84.8% accurate. A recent study using Framingham data with the same 10-year outcome also found logistic regression to have the highest AUC of five models (0.723) [31]. Three of the present authors also compared six machine-learning algorithms for predicting COVID-19 from eight simple variables in 136,294 records [32]. All six reached an accuracy of at least 0.945, yet their AUCs differed. The same caution applies here: accuracy can hide differences between models when most people do not have the outcome, so we also report AUC, recall, precision, and calibration.

### C. Clinical Relevance

The prototype is not ready to inform clinical decisions, but the results bear on how it should be developed.

#### 1) Home blood pressure monitoring

Out-of-office measurements can confirm hypertension when collected with validated devices and established protocols [9], and three consecutive days of twice-daily home readings already give a reliable estimate of home blood pressure [33]. A short average is therefore the comparator that any filter must beat, and ours did not do so consistently. A filter could still prove useful where averages may be weakest, such as irregular sampling or rapid change after a treatment is started, but this must be shown with real home readings.

#### 2) Action-effect estimates

The group-average estimate was close to the imposed change, but 26% of placebo users appeared to have a drop of at least 3 mmHg. An individual before-and-after comparison is not a causal estimate of treatment effect. This feature should not guide care.

#### 3) Patient engagement

We did not assess users’ understanding, behavior, or decisions, so any engagement benefit is a hypothesis.

### D. Missing Data and Subgroups

Median imputation was used, and sensitivity to missing-data handling is not reported. In exploratory subgroup analyses of the held-out test set, AUC was 0.694 (95% CI 0.637– 0.751) in men and 0.678 (0.612–0.751) in women. At the 20% threshold, recall was 52.1% (43.0–61.9%) in men, 35.4% (24.6–48.0%) in women, and 13.8% (5.2–22.7%) in people younger than 50 years. Performance heterogeneity and the effect of systematically unavailable measurements therefore remain uncertain.

### E. Limitations

- *Development-data provenance and representativeness*. The model used a publicly distributed Framingham-derived dataset rather than participant-level data obtained directly from the cohort. The file appears to derive from the NHLBI Framingham teaching dataset, whose documentation describes it as anonymized by methods it does not specify and as inappropriate for publication [34]; the results should be treated as a demonstration of method. The cohort is historical and not representative of all contemporary populations.
- *Outcome mismatch and validation limits*. The development endpoint is 10-year incident CHD, whereas the NHANES endpoint is heart-disease mortality. Discrimination and calibration from this analysis are not external validation for the development target, do not resolve transportability, and could not be corrected by recalibrating the intercept. Public-use linked mortality data also perturb selected cause-of-death and follow-up-time values [19].
- *Single-visit risk inputs*. The risk model was trained on one visit per person. Feeding it a twin’s filtered state is a reasonable approximation, not a validated use.
- *No real blood-pressure time series*. Blood-pressure tracking and classification at 130 mmHg were evaluated only in simulation, and the misclassification rates depend on the simulated distribution of pressures and noise. Real wearable data were used for heart rate only. Prospective or appropriately curated longitudinal home blood-pressure datasets are needed before making claims about tracking performance in patients.
- *Long gaps between measurements*. The engine is designed for daily readings. With visits years apart, its trend estimate can extrapolate too far. Even at 30 days the extrapolated trend was less accurate than the current level in simulation; a damped trend [35] may be more suitable.
- *Data privacy*. Home and wearable readings are sensitive health data. The prototype keeps them only in temporary session storage, and its security was not evaluated. A deployed twin would need stored readings to be protected; homomorphic encryption, which allows computation on encrypted data, is one approach to consider [36].
- *Survey design*. NHANES survey weights were used only in a sensitivity analysis of the AUC, and the confidence intervals do not account for the complex survey design. The main mortality analysis therefore describes the analytic sample and should not be interpreted as a US population estimate.

### F. Future Work

Next steps are to (1) verify the source dataset, cohort definitions, and outcome provenance; (2) evaluate the model against the same incident-CHD endpoint in an independent cohort, and separately benchmark it against contemporary equations in a common population; (3) extend the assessment of calibration, subgroup performance, missing-data handling, and clinical utility; (4) test filtering on real longitudinal home blood-pressure data; and (5) quantify uncertainty and avoid extrapolating trends across long gaps. Any evaluation using linked mortality should explicitly model its endpoint and survey design.

## V. Conclusion

In simulation, using repeated readings greatly reduced systolic error and misclassification at 130 mmHg compared with a single reading, but an adaptive Kalman filter did not improve on a 14-reading average. The accompanying CHD model had moderate discrimination and has not been externally validated for its intended outcome. Before clinical use, the twin needs evaluation on real home blood-pressure series, validation of its risk model against the same outcome in an independent cohort, and prospective evidence of clinical benefit.

## Data Availability

All source data are publicly available: the Framingham-derived dataset from Kaggle (https://www.kaggle.com/dsv/3493583), NHANES and the public-use Linked Mortality Files from the National Center for Health Statistics (https://wwwn.cdc.gov/nchs/nhanes/ and https://www.cdc.gov/nchs/data-linkage/mortality-public.htm), and PMData from Simula (https://doi.org/10.1145/3339825.3394926). Code, including the code that generates the simulated data, is available at https://github.com/pateltanvi2992/cardiovascular-digital-twin.

## Ethics Statement

This study used only de-identified, publicly available or open data (Framingham-derived dataset, NHANES public-use files, PMData) and simulated data.

## Data and Code Availability

The Framingham-derived dataset (Kaggle), NHANES and the Linked Mortality Files (National Center for Health Statistics), and PMData (Simula, CC BY-NC 4.0) are publicly available from their sources.

### Code

The application, fitted model parameters, and the training, NHANES, twin validation, and supplementary analysis scripts are available at https://github.com/pateltanvi2992/cardiovascular-digital-twin.

### App

An interactive demonstration that uses simulated data is available at https://pateltanvi2992.github.io/cardiovascular-digital-twin/. It is a research prototype and is not for clinical use.

## Acknowledgment

*Use of generative AI*: The authors used Claude Opus 5.6 (Anthropic) in preparing this work. It assisted with the workflow diagram (Fig. 1); with drafting and rephrasing text throughout the manuscript, including the abstract; with the literature search and reference formatting; with code for the supplementary analyses (confidence intervals, calibration, net benefit, subgroups, and comparisons with simple averages, threshold misclassification, sensitivity analyses, and the comparison with age alone) and for Figs. 2 and 3; with checking reported results against the code and data; and with LATEX formatting. The authors reviewed and edited the AI-assisted text, figures, code, and results, and take full responsibility for the content of this article.

## Author Contributions

T. Patel: conceptualization, software, formal analysis, and writing of the original draft. D. Patel: methodology, and review and editing. H. El-Sayed, V. Shandilya and K. Sarker: supervision, and review and editing.

